# Hypertension Control And Management In Tertiary Care In India – A Cross-Sectional Study

**DOI:** 10.64898/2026.12.08.26369943

**Authors:** Anshika Mittal, Shwetha Rajaram, Gautam Satheesh, Aman Rastogi, Ritika Khan, Rashmi Pant, Rupasvi Dhurjati, Krishna Nandakumar, Rakesh Kumar Sahay, Viswanathan Mohan, Aneesh Basheer, Jayagopal Pathiyil Balagopalan, Deepalaxmi Rathakrishnan, Mark D Huffman, Andrew Moran, Dorairaj Prabhakaran, Balram Bhargava, Gangadhar Taduri, Venkateswara Rao Avula, Sandeep Bansal, Padinhare P Mohanan, Stephen Jan, Anthony Rodgers, Vivekanand Jha, Abdul Salam

## Abstract

**Background:** Hypertension affects nearly one-third of adults in India. Effective blood pressure (BP) lowering therapies are widely available, yet BP control remains poor. There is a pressing need for effective, tolerable and cost-effective implementation strategies. As part of the formative phase for an effectiveness-implementation research study, we estimated the prevalence of blood pressure (BP) control, identified factors associated with BP control, and assessed hypertension management practices and costs.

**Methods:** We conducted a cross-sectional study by consecutively enrolling adults with hypertension attending outpatient departments of eight tertiary care public and private hospitals in three states in India. Data on demographics, comorbidities, lifestyle behaviours, treatment patterns, BP measurements and laboratory investigations were collected through participant interviews and review of their health records. BP control was defined as systolic BP <140 mmHg and diastolic BP <90 mmHg (<140/90 mmHg). In an exploratory multivariable mixed-effects logistic regression analysis, with site as a random intercept, we identified factors associated with BP control.

**Results:** Participants were enrolled from September 2024 to January 2025. Among 800 enrolled participants (mean age 58 years; 42% female), 92% were previously diagnosed and the remaining 8% were newly diagnosed. BP control among previously diagnosed participants was 40% (95% CI, 37% to 44%). In multivariable mixed-effects logistic regression analysis, factors such as salt consumption (>=5 grams) and not receiving any antihypertensive drug were significantly associated with lower odds of BP control, however, these associations were not robust in the overall model and should be considered exploratory (joint Wald test p=0.26). Most participants were on monotherapy (47%) or dual therapy (30%); single-pill combinations (SPCs) were received by only 16% participants overall, corresponding to 30% of those receiving two or more drugs. Provider related therapeutic inertia was substantial: 73% (280/386) of the treated participants with uncontrolled BP received no treatment modification at the visit at which they were enrolled in this study. Self-reported adherence to antihypertensive drugs was high. The median cost of antihypertensive therapy was Indian Rupees 22 per participant per day (interquartile range 8 to 28). Among 478 participants with past-year BP measurements, only 28% had all measurements at control, and 41% had none at control.

**Conclusion:** BP control is suboptimal in tertiary care settings in India. Limited use of combination therapy and high provider related therapeutic inertia are likely key treatment-related barriers. Standardised, simplified treatment protocols based on SPCs may help address these barriers and improve hypertension management and BP control in India.

## Introduction

Hypertension is a major global health problem and a leading modifiable risk factor for cardiovascular diseases (CVD) and death (1). In India, the prevalence of hypertension is estimated at approximately 30%, affecting more than 300 million adults, and it accounts for over a quarter of all deaths (2). Deaths attributed to hypertension have more than doubled in recent decades, underscoring the urgent need for effective strategies to address this public health challenge (1).

Despite robust evidence of the benefits of blood pressure (BP) lowering in preventing CVD events and death, BP control (to <140/90 mmHg) remains suboptimal in India at all levels of care. In tertiary settings, BP control among treated participants ranged from 10% to 54% (3,4). In primary care settings, in resource-intensive programs like the Indian Hypertension Control Initiative (IHCI), BP control among treated participants was 50% (5,6). These findings highlight the pressing need for scalable and cost-effective interventions and implementation strategies to improve hypertension treatment and control.

In effectiveness-implementation research, formative research serves as a crucial precursor to pragmatic interventional trials, particularly when designing and evaluating interventions to improve health outcomes (7). In the context of research for improving hypertension treatment and control, formative research provides critical insights into participant characteristics, current management practices, and the barriers faced by healthcare providers, participants, and other stakeholders. These insights are essential for developing context-specific, tailored interventions to address these challenges, which can then be evaluated in clinical trials for their effectiveness.

The New Standardised TrEatment Protocol (NewSTeP), an effectiveness-implementation study, aims to develop and evaluate a novel treatment protocol to enhance hypertension treatment and control. This cross-sectional study is part of the formative research of the NewSTeP study, which was conducted with the objective of understanding the context of hypertension care to guide intervention development and evaluation. Specifically, the study had three objectives: 1) to estimate the prevalence of BP control in routine tertiary care settings; 2) to identify factors associated with BP control; and 3) to assess hypertension management practices and cost.

## Methods

This manuscript is developed adhering to the STROBE statement checklist (8).

### Study design and settings

This was a cross-sectional study conducted in the outpatient departments of eight tertiary care hospitals (henceforth sites) in three Indian states: Telangana, Tamil Nadu, and Kerala. These hospitals were selected based on geographic diversity, type of healthcare facility (public, private; general medicine, cardiology, diabetes department), feasibility of conducting the study and willingness of the sites to participate.

### Participants

Eligible participants were adults aged ≥18 years with either a documented diagnosis of hypertension (with or without treatment for hypertension), no documented diagnosis but on treatment for hypertension, or newly diagnosed hypertension on the day of enrolment in this study. Hypertension was defined as persistently elevated SBP ≥140 mmHg and/or DBP ≥90 mmHg and/or using antihypertensive drug(s) for BP lowering. Eligibility was confirmed by reviewing medical records and participant interview. Participants using antihypertensive drugs for non-hypertensive conditions (e.g., benign prostatic hyperplasia, migraine) were not included. Participants were recruited sequentially during routine outpatient visits to ensure all eligible participants had an opportunity to participate.

### Outcomes

The primary outcome was prevalence of BP control, defined as percentage of participants with clinic SBP <140 mmHg and DBP <90 mmHg (<140/90 mmHg) on the day of enrolment in this study. Secondary outcomes were factors associated with BP control (sociodemographic, clinical, behavioural, healthcare-access and treatment-related covariates); BP control in the last one year (the proportion of a participant’s documented clinic BP readings in the 12 months before enrolment that met the BP control definition); antihypertensive drug use pattern (the number and combinations of antihypertensive drugs prescribed [monotherapy, dual, or triple or more], and whether given as single-pill combinations, ascertained from medical records); provider related therapeutic inertia (defined as no modification to treatment despite uncontrolled BP [systolic BP ≥140 mmHg or diastolic BP ≥90 mmHg]); adherence to antihypertensive drugs (self-reported use in the seven days before enrolment ); cost of antihypertensive drug therapy (the daily cost of the prescribed regimen per participant, in Indian Rupees based on maximum retail price per pill); patterns in non-pharmacological management (lifestyle advice reportedly received from healthcare professionals for salt reduction, physical activity, tobacco and alcohol use, healthy diet, and self-reported adherence to lifestyle modifications); laboratory monitoring (the proportion of participants who underwent hypertension guidelines recommended laboratory investigations in the preceding year, ascertained from medical records); and home BP monitoring (ownership of a home BP device and the frequency of self-monitoring).

### Data sources and measurements

Trained research personnel at the participating sites collected data using a standardized data collection form adapted from the WHO STEPwise approach to Surveillance (STEPS) questionnaire (9). Data were collected through face-to-face interviews with participants and review of their medical records in their possession. Data collectors received training on participant interviews, data collection and measurements. Lifestyle and behavioural data were self-reported by the participants, and data on prescribed medications, comorbidities, and diagnosis date were collected from the medical records and if not available self-reported by the participant. BP values from the past year were collected from the medical records and BP was measured at enrolment using the BP measurement device available at the site, up to 3 readings were taken at 1 minute intervals, and the average of all available readings was used in the analysis. Height and weight were collected from the recent medical records or, if not available, measured at enrolment visit. Collected data were transcribed from paper form to electronic case record form (eCRF) and de-identified prescriptions were uploaded to the eCRF for remote source verification for accuracy.

### Bias mitigation

To minimise risk of bias, multiple strategies were employed. Selection bias was minimised by inviting and enrolling all eligible participants consecutively. Potential data collection bias was minimised by using a standardised data collection form and data collection methods, and trained data collectors. Misclassification of participants into incorrect categories of eligibility and exposure was minimized by applying pre-established classification criteria. Interviewer bias was minimised by training research staff. Recall bias was minimised by focusing on recent behaviours, and cross-verifying with medical records. Primary outcome and its analysis method were prespecified and followed a common standard approach. Data on key confounders were collected and used in sub-group and regression analysis.

### Sample size

The sample size was calculated based on previous studies reporting BP control rates ranging from 23% (community-based) to 43% (healthcare facility-based) (10,11). Assuming a BP control prevalence of 50% (conservative approach) and an intra cluster correlation of 0.01 (12), a total of 800 participants across eight sites was needed to provide a 95% confidence level with a margin of error of ±5%. Each participating site targeted 100 enrolled participants.

### Statistical analysis

Continuous data (e.g., systolic and diastolic BP, age, and duration of hypertension) were summarised descriptively as mean with standard deviation or median with interquartile range and categorised for subgroup analysis where appropriate (e.g., age: <50 years, and ≥50 years) to explore variations in mean BP and BP control among different demographic and clinical subgroups. Categorical data for participant characteristics, laboratory parameters as well as pharmacological management, including treatment regimen, adherence and cost, were summarised as frequencies and percentages.

An exploratory multivariable mixed-effects logistic regression analysis, which included study site as a random intercept, was used to assess the factors associated with BP control. We selected covariates in advance based on their clinical importance, current research, and epidemiological frameworks related to hypertension. These covariates included sociodemographic, clinical, behavioural, healthcare access, and treatment-related factors. Any missing data were reported but not imputed. P-values were considered significant at two-sided 5% level.

## Results

### Participant characteristics

Participants were enrolled and data were collected between September 2024 and January 2025. Details of participant characteristics are summarised in *Table 1* and *Supplementary Table S1*. Of the 800 participants enrolled, 42% were female, mean (standard deviation [SD]) age was 58 (13) years (74% were over 50 years), and body mass index was 26.2 (4.8) kg/m². Most participants (76%) resided in urban areas, and 66% lacked health insurance. Regarding lifestyle behaviours, 8% reported using tobacco currently, and 8% reported consuming alcohol currently. The most common concomitant conditions were diabetes mellitus in 64% and dyslipidaemia in 26%, and both in 20%. The reason for high prevalence of concomitant diabetes was that two of the eight recruitment sites were diabetes practices. Excluding those two sites, the prevalence of concomitant diabetes mellitus was 53%.

**Table 1.**
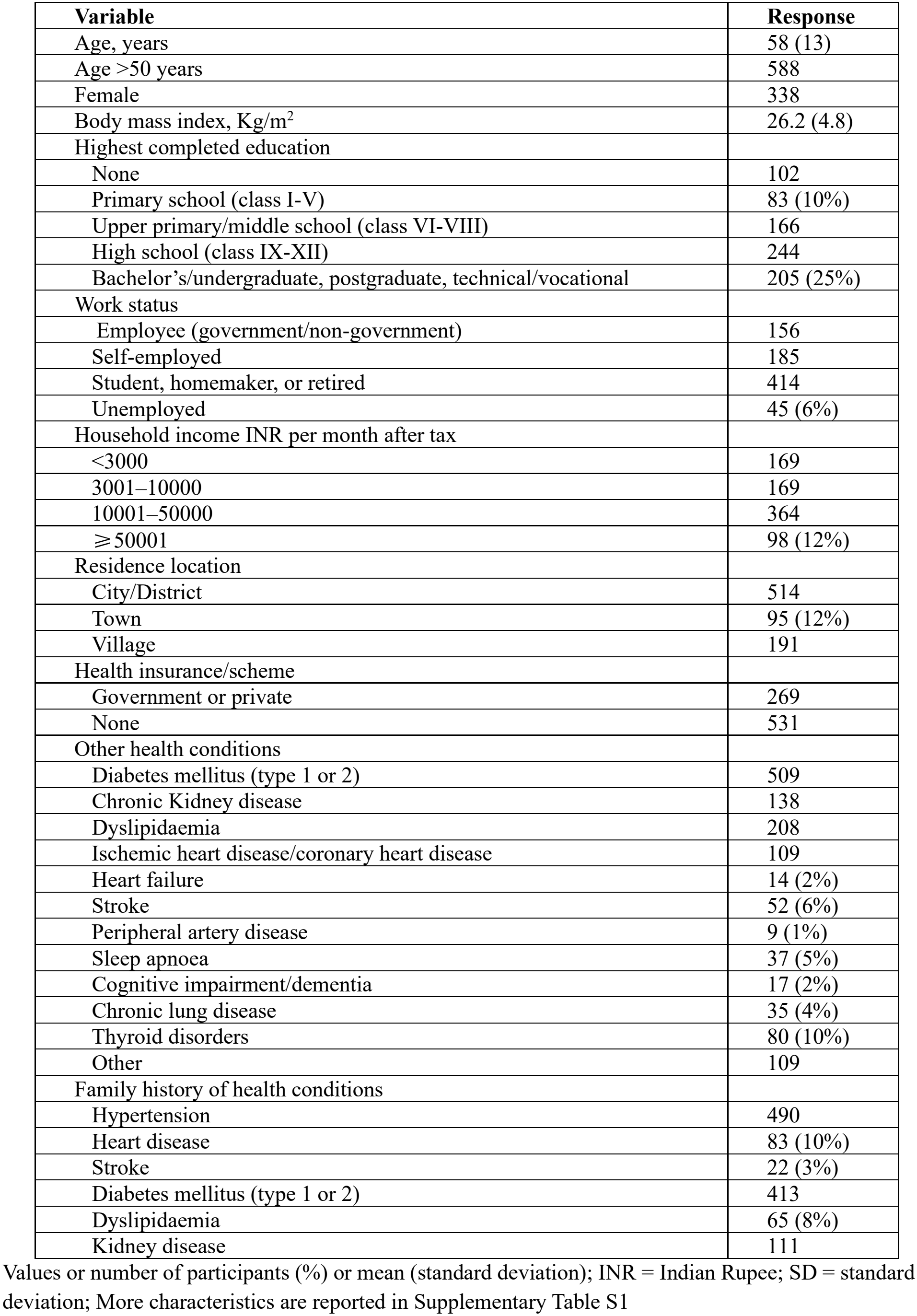
Participant Characteristics.

| **Variable** | **Response** |
|---|---|
| Age, years | 58 (13) |
| Age >50 years | 588 |
| Female | 338 |
| Body mass index, Kg/m<sup>2</sup> | 26.2 (4.8) |
| Highest completed education |  |
| None | 102 |
| Primary school (class I-V) | 83 (10%) |
| Upper primary/middle school (class VI-VIII) | 166 |
| High school (class IX-XII) | 244 |
| Bachelor’s/undergraduate, postgraduate, technical/vocational | 205 (25%) |
| Work status |  |
| Employee (government/non-government) | 156 |
| Self-employed | 185 |
| Student, homemaker, or retired | 414 |
| Unemployed | 45 (6%) |
| Household income INR per month after tax |  |
| <3000 | 169 |
| 3001–10000 | 169 |
| 10001–50000 | 364 |
| ≥50001 | 98 (12%) |
| Residence location |  |
| City/District | 514 |
| Town | 95 (12%) |
| Village | 191 |
| Health insurance/scheme |  |
| Government or private | 269 |
| None | 531 |
| Other health conditions |  |
| Diabetes mellitus (type 1 or 2) | 509 |
| Chronic Kidney disease | 138 |
| Dyslipidaemia | 208 |
| Ischemic heart disease/coronary heart disease | 109 |
| Heart failure | 14 (2%) |
| Stroke | 52 (6%) |
| Peripheral artery disease | 9 (1%) |
| Sleep apnoea | 37 (5%) |
| Cognitive impairment/dementia | 17 (2%) |
| Chronic lung disease | 35 (4%) |
| Thyroid disorders | 80 (10%) |
| Other | 109 |
| Family history of health conditions |  |
| Hypertension | 490 |
| Heart disease | 83 (10%) |
| Stroke | 22 (3%) |
| Diabetes mellitus (type 1 or 2) | 413 |
| Dyslipidaemia | 65 (8%) |
| Kidney disease | 111 |

Values or number of participants (%) or mean (standard deviation); INR = Indian Rupee; SD = standard deviation; More characteristics are reported in Supplementary Table S1

### Blood pressure control and associated factors

BP control among previously diagnosed participants (n=739, 92%) was 40% (95% CI, 37% to 44%). Meaningful differences in BP control (>5%) were observed across several subgroups with at least >100 participants per subgroup, and clearly separated confidence intervals (Figure 1, Supplementary Table S2). These are unadjusted comparisons that were not corrected for multiple testing; they should therefore be interpreted alongside, rather than ahead of, the adjusted regression analysis presented below. Participants aged 50 years or older had higher BP control than those aged under 50 years (42% vs 30%). Participants who consumed ≥5 grams salt had lower BP control than those who consumed <5 grams of salt daily (37% vs 49%). Participants who did not consume red meat had higher BP control compared with those who consumed red meat (52% vs 34%). Participants living with hypertension for five years or more had higher BP control than those diagnosed for <5 years (45% vs 35%). Finally, BP control was higher among participants with dyslipidaemia than among those without dyslipidaemia (55% vs 35%). Among participants who were receiving antihypertensive drugs as single-pill combinations (SPCs) (108), BP control was 48% (52/108) and it was 41% (230/560) among those receiving separate pills.

**Figure 1.**
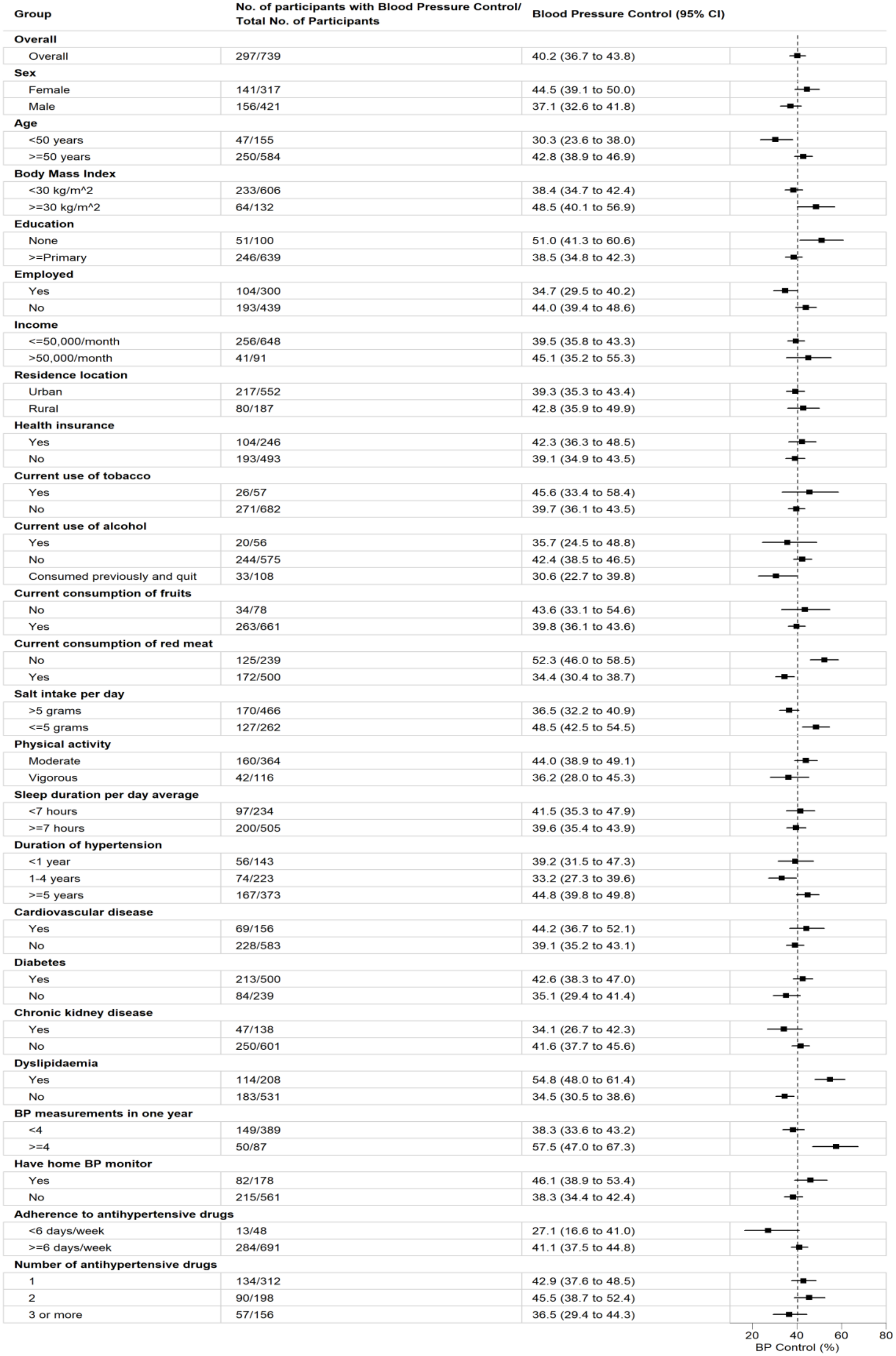
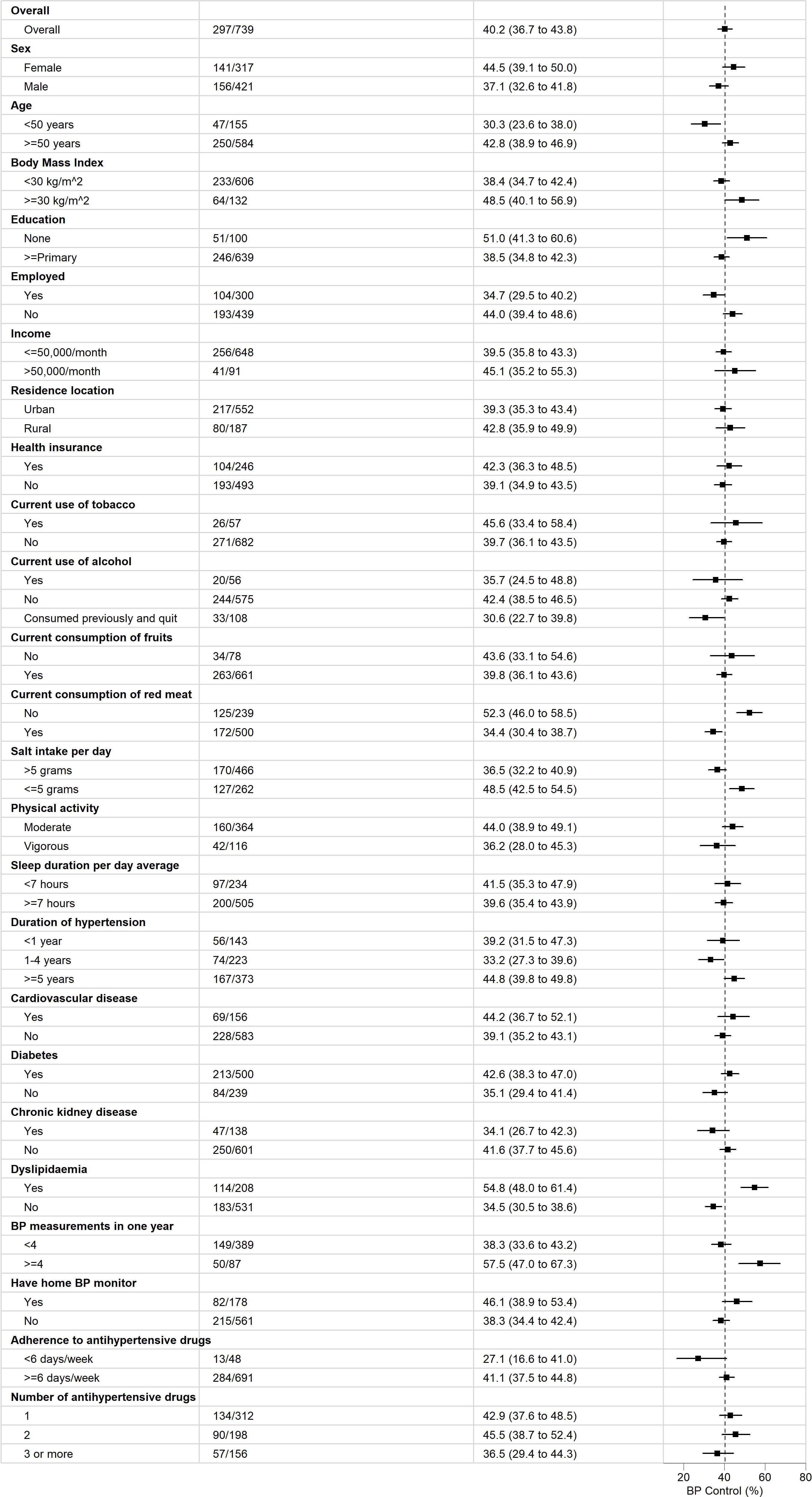
Blood Pressure control in subgroups. Among old cases of hypertension (Previous documented diagnosis of hypertension and taking antihypertensive drugs/ Previous documented diagnosis of hypertension but not taking antihypertensive drugs). BP control defined as systolic BP <140 mmHg and diastolic BP <90 mmHg at the study visit.

In multivariable mixed-effects logistic regression analysis, factors such as salt consumption (>=5 grams) and not receiving any antihypertensive drug were significantly associated with lower odds of BP control (adjusted odds ratio 0.66, 95% CI 0.45 to 0.97; p=0.035 and adjusted odds ratio 0.51, 95% CI 0.26 to 0.97; p=0.042) , although the joint Wald test of all covariates in the model was not significant (p=0.26); these associations should therefore be interpreted as exploratory and hypothesis-generating (Supplementary Table S3).

A total of 478 participants had at least one previous BP measurement in the last one year, the median (interquartile range) number of measurements per participant (excluding the enrolment day BP measurement) was 2 (1, 3). Across these BP measurements only 43% were at control. At the participant level, the proportion of past-year measurements at control varied: 41% of participants had none at control, 10% had some but fewer than half at control, and 11% had exactly half at control, 11% had more than half but not all at control, and 28% had all measurements at control.

### Hypertension management practices

#### Pharmacological management

At the time of enrolment into the study, 83% (666) of the participants had a previous diagnosis of hypertension and were on antihypertensive drugs, 9% (73) were untreated but had a previous diagnosis, the remaining 8% (61) were diagnosed with hypertension on the day of enrolment including two participants who were already receiving antihypertensive medication. Thus, 84% (668/800) of participants were receiving antihypertensive medication at enrolment. Of these 47% were on one drug (monotherapy), 30% were on two drugs (dual therapy), and 16% were on three drugs (triple therapy) and the remaining were on more than three drugs *(Table 2*). Most common monotherapy, dual and triple therapy were telmisartan, amlodipine + telmisartan, and cilnidipine + metoprolol + telmisartan. Overall, 16% (108/668) participants were prescribed SPCs and among those receiving two or more drugs (355/668), 30% (108/355) were prescribed SPCs. Regarding adherence to antihypertensive drugs, 12% reported missing at least one dose in the past week.

**Table 2.**
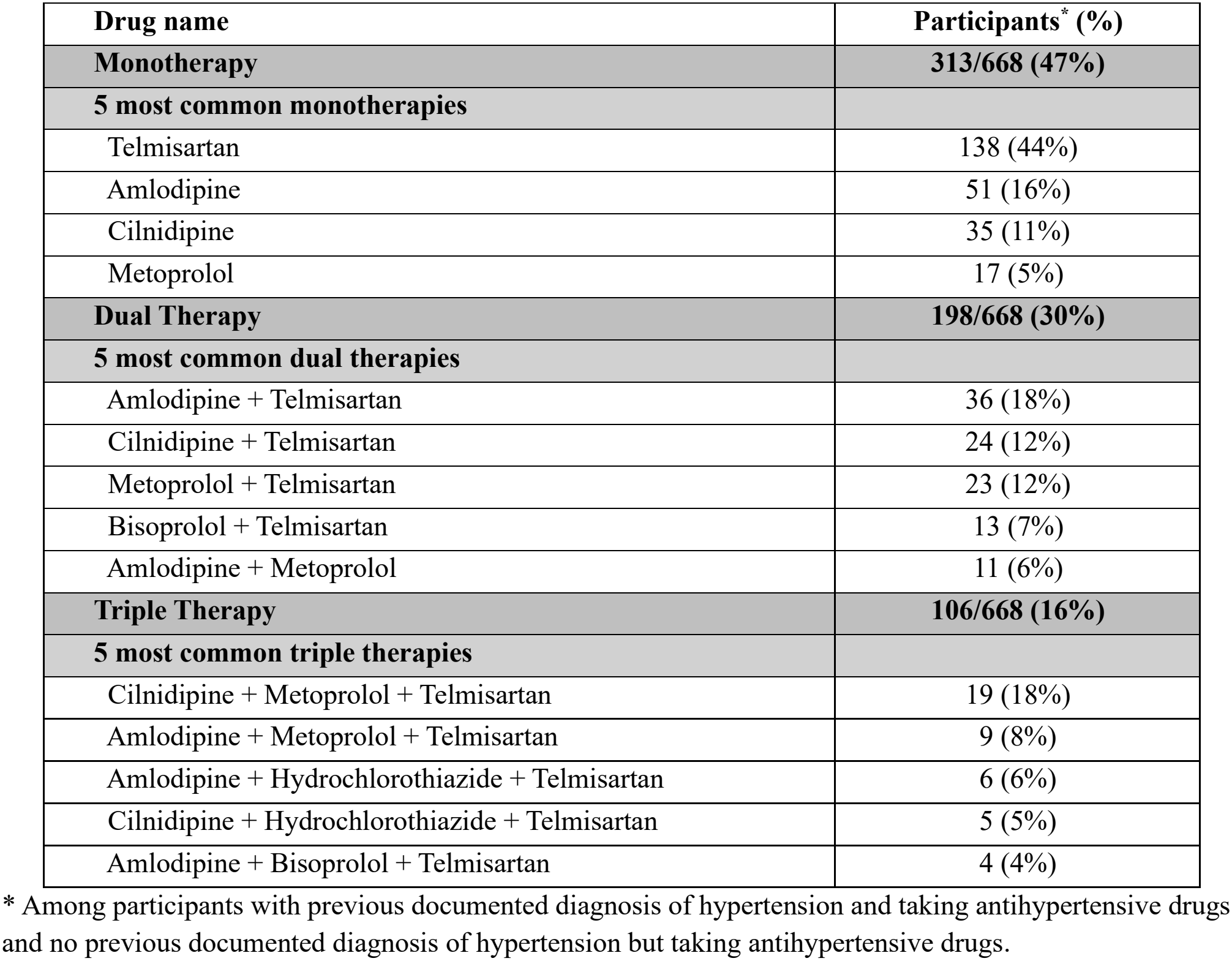
Use of Antihypertensive Drugs.

| **Drug name** | **Participants<sup>\*</sup> (%)** |
|---|---|
| **Monotherapy** | **313/668 (47%)** |
| **5 most common monotherapies** |  |
| Telmisartan | 138 (44%) |
| Amlodipine | 51 (16%) |
| Cilnidipine | 35 (11%) |
| Metoprolol | 17 (5%) |
| **Dual Therapy** | **198/668 (30%)** |
| **5 most common dual therapies** |  |
| Amlodipine + Telmisartan | 36 (18%) |
| Cilnidipine + Telmisartan | 24 (12%) |
| Metoprolol + Telmisartan | 23 (12%) |
| Bisoprolol + Telmisartan | 13 (7%) |
| Amlodipine + Metoprolol | 11 (6%) |
| **Triple Therapy** | **106/668 (16%)** |
| **5 most common triple therapies** |  |
| Cilnidipine + Metoprolol + Telmisartan | 19 (18%) |
| Amlodipine + Metoprolol + Telmisartan | 9 (8%) |
| Amlodipine + Hydrochlorothiazide + Telmisartan | 6 (6%) |
| Cilnidipine + Hydrochlorothiazide + Telmisartan | 5 (5%) |
| Amlodipine + Bisoprolol + Telmisartan | 4 (4%) |

\* Among participants with previous documented diagnosis of hypertension and taking antihypertensive drugs and no previous documented diagnosis of hypertension but taking antihypertensive drugs.

Among participants receiving antihypertensive drugs, 58% (386/668) had uncontrolled BP on the day of enrolment into the study, and of those, only 27% (106/386) had modifications to their antihypertensive drugs, i.e., provider related therapeutic inertia was observed in 73% (280/386) of participants. Common treatment modifications were adding a new antihypertensive drug (33%), discontinuation of current drug and adding a new drug (18%), change in dose of current drug (15%), discontinuation of a current drug (13%) and smaller percentages for other types *(Supplementary Table S4*). Among participants who had past-year BP measurements and were receiving antihypertensive drugs, 42% (186/447) had none of their BP measurements at control, and of these, only 26% (49/186) had modifications to their antihypertensive drugs, that is provider related therapeutic inertia in 74% of participants.

Of the 59 participants who were newly diagnosed and were not receiving antihypertensive treatment, 97% (57/59) were initiated on antihypertensive drugs: 54% on monotherapy, 30% on dual therapy and 16% on triple therapy. Most common monotherapy, dual therapy and triple therapies were telmisartan, chlorthalidone + telmisartan, and cilnidipine + hydrochlorothiazide + telmisartan (*Supplementary Table S5*).

Median cost of antihypertensive therapy per day per participant was Indian Rupee 22 (interquartile range [IQR] 8 to 28). For monotherapy, dual, and triple therapy, it was INR 10 (IQR: 5 to 14), 22 (IQR: 14 to 26), and 34 (IQR: 21 to 41) respectively.

#### Non-pharmacological management

Overall, 83% reported receiving advice from a healthcare provider to reduce salt intake and 69% were advised to engage in regular physical activity. Additionally, 8% received advice to quit tobacco use, 9% received advice to reduce alcohol consumption, and 66% were advised to adopt a diet low in trans fats and added sugar. Adherence to lifestyle changes was suboptimal, with only 48% reporting engagement in physical activity of ≥ 150 minutes per week, and only 34% maintaining a low-sodium diet.

#### Blood pressure and laboratory monitoring

Among those who were previously diagnosed with hypertension (739/800), 64% had their BP measured at least once in the last year, 24% owned a BP measurement device, and of those, 99% regularly monitored BP at home. In the last one year, the majority (577/739; 78%) had undergone testing for their fasting/random sugar or glycosylated haemoglobin (HbA1C), serum creatinine (483/739; 65%), complete blood count (448/739; 61%), complete urine examination (432/739; 58%), sodium (359/739; 49%), potassium (359/739; 49%), lipid profile (one or more of LDL-c, total-c, HDL-c or triglycerides) (343/739; 46%), and ECG (electrocardiogram) (243/739; 33%).

## Discussion

This cross-sectional study of adults with hypertension reveals low levels of BP control (40%) despite high treatment coverage, i.e., 84% of participants were receiving antihypertensive therapy. The adjusted analysis did not provide evidence of an overall association between the included covariates and BP control (joint Wald test, p = 0.26).There was a predominance of monotherapy and low use of SPCs. Additionally, there was high therapeutic inertia, where nearly two-thirds of participants’ treatment was not intensified despite uncontrolled BP.

The 40% BP control in our study is consistent with the estimates reported in recent Indian cohorts among those aware of their hypertension (10,16) as well as cross-sectional studies done in tertiary care hospitals (3,4). Our control estimates are slightly lower than that reported by the IHCI in its early outcomes (43%), but higher than the 28% reported in the more recent household survey (11,17). Findings from the Fifth National Family Health Survey (2019–2021) reported poor treatment rates (∼50%) among those diagnosed, with higher treatment coverage rates in South India (2). IHCI also highlights higher treatment coverage in districts in South India (17). The high treatment rates observed in our study, drawn from South Indian settings, confirm this regional pattern.

High treatment coverage alone did not translate into high control, as regimen type, treatment inadequacy, and misalignment with evidence-based guideline recommendations likely contributed to poor BP control. Among the newly diagnosed participants in our study, the majority (54%) of the participants received initial monotherapy. All major international clinical practice guidelines now recommend initiating treatment with a combination for most participants (18,19). In contrast, Indian guidelines and all state-specific standardised treatment protocols (STPs) under IHCI continue to recommend treatment initiation with monotherapy (20,21). Guidelines also strongly recommend treatment with SPCs over separate pills, given their utility in improving adherence, reducing pill burden, and improving BP control. The use of SPCs was low (16%), despite wide market availability and comparable costs in India (22). While self-reported adherence appeared relatively high, the limitations of self-reporting must temper the interpretation.

Previous studies in India commonly report amlodipine as the most prescribed monotherapy, (23,24) consistent with the IHCI protocols, which all begin with initial monotherapy with calcium channel blockers (CCBs) (21). A previous analysis of India’s private retail market also showed that CCBs were the most sold monotherapy (25). However, in this study, the use of telmisartan, an angiotensin II receptor blocker (ARB), was higher than any CCB. The divergence may reflect local prescribing patterns.

Poor BP control was further compounded by provider related therapeutic inertia, which was high. Therapeutic inertia is a known significant barrier to optimal hypertension treatment (26). Previous studies have identified several patient-related factors (older age, mild hypertension, and being already on combination therapy) and a few provider-related factors (patient load, being a senior provider) as predictive indicators of therapeutic inertia (27,28). In the Indian context, however, therapeutic inertia suggests a deeper structural problem largely precipitated by system- and practice-level constraints: fragmented follow-up, absence of STPs, limited consultation time in a busy outpatient environment, and misplaced reliance on monotherapy even when combination therapy is indicated. The IHCI findings support this interpretation (11). The Health and Wellness Centres (HWCs) in IHCI have achieved higher BP control and lower missed visit rates than the district hospitals and other higher-level facilities following decentralization of hypertension care (5). Thus, these findings suggest that protocol-based hypertension management delivered through primary care can improve treatment outcomes (29). In such contexts, clinicians often default to maintaining the status quo, inadvertently perpetuating poor control despite ongoing treatment.

Together, poor adherence to guidelines and high provider related therapeutic inertia suggest that regimen choice and clinical decision-making, rather than detection or treatment initiation, are the principal barriers to optimal hypertension control in tertiary care settings. One potential solution to address these barriers is the use of STPs. STPs offer the most practical and scalable solution in resource-limited settings like India, by simplifying treatment regimens, reducing unwanted clinical variability, and providing clear titration triggers (20). STPs specify drugs and doses at each step, and those not achieving BP control progress to the next step, thus minimising subjective clinical judgment and therapeutic inertia. IHCI has already demonstrated the feasibility and real-world effectiveness of implementing STPs in India’s primary care settings (11,17). IHCI STPs are based on initial monotherapy; however, economic analyses suggest that adopting initial SPC-based protocols is feasible within India’s primary care budgets, potentially improving both adherence and BP control (22).

Several limitations of our study warrant consideration. All participating sites were located in South India, limiting generalizability to other regions, particularly those with lower treatment coverage. Further, there may also be large within-state variability, as previously reported in India (2). Reliance on self-reported behavioural factors, such as medication adherence, may introduce the possibility of social desirability bias. The relatively small sample size limits the precision of our estimates. The participating site staff identified and enrolled participants at each site, so the risk of selection bias cannot be ruled out entirely. The past-year BP control measure may also be subject to reverse causality, as participants with poorer control are more likely to be recalled for additional visits and BP measurements. Finally, findings of cross-sectional analytical study design at best are hypothesis generating for evaluating the association between exposure and outcome and therefore should be interpreted with caution. Despite these limitations, our study presents valuable insights into understanding the care cascade failure behind the persistently poor BP control in India.

## Conclusion

This cross-sectional study across three South Indian states reveals poor BP control even in tertiary care hospitals and with high treatment coverage among the diagnosed population. Key drivers of this care-cascade failure included misalignment with guideline recommendations and therapeutic inertia, rather than detection or treatment initiation. Because this was a cross-sectional study, these findings are hypothesis-generating and warrant prospective evaluation; they nonetheless support the case for implementing and evaluating simplified STPs based on guideline-recommended combination therapy with SPCs, aimed at reducing therapeutic inertia, standardising clinical decision-making, and improving BP control at scale.

## Acknowledgments

The authors acknowledge Dr. Arpita Ghosh and Prof. Prabhdeep Kaur for their valuable advice and guidance on the design and conduct of the study.

## Author Contributions

Abdul Salam conceived and designed the study. Vivekanand Jha provided the oversight. Anshika Mittal led the overall study. Anshika Mittal, Shwetha Rajaram, Gautam Satheesh, drafted the manuscript. Anshika Mittal, Aman Rastogi, Ritika Khan analysed the data. All the authors provided substantial input to the analysis and revisions to the manuscript. The corresponding author attests that all listed authors meet authorship criteria and that no others meeting the criteria have been omitted. Anshika Mittal is responsible for the overall content as guarantor.

## Data Availability

De-identified participant data and the data dictionary may be available from the corresponding author on reasonable request, subject to ethics approval and applicable data-sharing agreements.

## Ethical Approval and Patient Consent Statement

The study was approved by the institutional ethics committee of The George Institute for Global Health India (Project Number: 10/2025). All necessary ethics approvals and/or site-specific permissions were also obtained from the participating hospitals before participant recruitment and data collection. The participant information sheet and consent forms in English and relevant local languages were used to obtain informed written consent from the participants before collecting the data.

