## Supplemental tables S1 to S5 for "Hypertension Control And Management In Tertiary Care In India – A Cross-Sectional Study"

### Supplementary File

***Table S1. Participant Characteristics (Extended)***

| **Tobacco use (current)** | Response |
| --- | --- |
| - Yes smoking only | 49 (6%) |
| - Yes chewing/snuffing only | 8 (1%) |
| - Yes both | 4 (1%) |
| - No | 739 (92%) |
| **Tobacco use (past)** | |
| - Yes smoking only | 105 (13%) |
| - Yes chewing/snuffing only | 15 (2%) |
| - Yes both | 3 (0.4%) |
| - No | 677 (85%) |
| **Alcohol consumption** | |
| - Regularly/occasionally | 60 (8%) |
| - Never consumed | 629 (79%) |
| - Consumed previously and quit | 111 (14%) |
| Fruit consumption, days/week | 2.9 (SD-2.1) |
| Vegetable consumption, days/week | 5.9 (SD-1.3) |
| Red meat consumption, days/week | 1.4 (SD-1.4) |
| **Salt consumption** | |
| - >=5 grams | 516 (64%) |
| - <5 grams | 263 (33%) |
| - 0 grams | 7 (1%) |
| - Don’t know | 14 (2%) |
| Moderate physical activity for ≥150 minutes/week | 384 (48%) |
| Vigorous physical activity for ≥75 minutes/week | 121 (15%) |
| Muscle strength exercise ≥twice/week | 115 (14%) |
| Sleep duration/day, hours | 7.2 (SD-1.5) |
| Sitting/reclining time, hours | 7.8 (SD-4) |
| Duration of hypertension, years | 7.5 (SD-7.4) |
| **BP measurements in the past year** | **1.5 (SD-1.5)** |
| **Have BP measurement device at home** | **179 (22%)** |
| **Ever measured BP at home** | **230 (29%)** |
| **Measured BP at least once in the last year** | **478 (60%)** |
| **Ever used ambulatory blood pressure monitor** | **20 (3%)** |
| **On antihypertensive drug at the time of enrolment in the study** | **668 (84%)** |
| **Lifestyle advice given in the last healthcare facility visit** | |
| - Stop tobacco use | 60 (8%) |
| - Stop harmful use of alcohol | 69 (9%) |
| - Engage in regular physical activity | 549 (69%) |
| - Eat a diet low in salt | 665 (83%) |
| - Eat a diet low in trans fats | 524 (66%) |

| | |
|---|---|
| **Medication adherence (days missed in the past week)** | **2.2 (SD-1.5)** |
| **Had laboratory test in the last year** | |
| - Fasting or random blood sugar or glycosylated haemoglobin | 586 (73%) |
| - Complete blood count | 455 (57%) |
| - Complete urine examination | 436 (55%) |
| - Lipid profile (one or more of LDL-c, total-c, HDL-c or triglycerides) | 347 (44%) |
| - Creatinine | 488 (61%) |
| - Sodium | 363 (45%) |
| - Potassium | 363 (45%) |
| - Electrocardiogram | 248 (31%) |
| - Liver function test (ALT, AST) | 310 (39%) |

Data are N (%) or mean (SD)

***Table S2. Blood pressure and blood pressure control in participant subgroups***

| **Participants** | **N** | **SBP Mean (SD)** | **DBP Mean (SD)** | **BP Control*** | |
| --- | --- | --- | --- | --- | --- |
| | | | | **n/N (%)** | **95% CI** |
| **Overall** | 739 | 139.1 (18.0) | 83.0 (11.3) | 297/739 (40.2%) | 36.8%, 43.8%|
| **Sex**[†] | | | | | |
| Male | 421 | 140.2 (17.4) | 84.3 (12.0) | 156/421 (37.1%) | 32.7%, 42% |
| Female | 317 | 137.5 (18.7) | 81.4 (10.2) | 141/317 (44.5%) | 39%, 49.8% |
| **Age** | | | | | |
| <50 years | 155 | 139.3 (19.0) | 88.0 (11.1) | 47/155 (30.3%) | 23.6%, 38% |
| >=50 years | 584 | 139.0 (17.8) | 81.7 (11.0) | 250/584 (42.8%) | 38.9%, 46.9% |
| **BMI**[††] | | | | | |
| <30 kg/m2 | 606 | 139.5 (18.2) | 83.0 (11.2) | 233/606 (38.4%) | 34.6%, 42.3% |
| >=30 kg/m2 | 132 | 137.2 (17.3) | 83.2 (11.9) | 64/132 (48.5%) | 40.6%, 57.2% |
| **Education** | | | | | |
| None | 100 | 135.3 (18.1) | 80.0 (10.7) | 51/100 (51.0%) | 41.3%, 60.6% |
| >=Primary | 639 | 139.7 (18.0) | 83.5 (11.3) | 246/639 (38.5%) | 34.9%, 42.4% |
| **Employed** | | | | | |
| Yes | 300 | 139.6 (17.5) | 85.9 (11.5) | 104/300 (34.7%) | 29.7%, 40.5% |
| No | 439 | 138.7 (18.4) | 81.1 (10.8) | 193/439 (44.0%) | 39.3%, 48.5% |
| **Income** | | | | | |

| | | | | | |
|---|---|---|---|---|---|
| <=50,000/month | 648 | 139.4 (18.0) | 83.3 (11.2) | 256/648 (39.5%) | 35.9%, 43.4% |
| >50,000/month | 91 | 136.8 (18.5) | 81.0 (11.7) | 41/91 (45.1%) | 35.2%, 55.3% |
| **Residence location** | | | | | |
| Urban | 552 | 139.1 (17.1) | 83.2 (10.6) | 217/552 (39.3%) | 35.3%, 43.4% |
| Rural | 187 | 139.1 (20.6) | 82.4 (13.2) | 80/187 (42.8%) | 36.1%, 50.2% |
| **Health insurance** | | | | | |
| Yes | 246 | 141.0 (20.8) | 82.4 (11.5) | 104/246 (42.3%) | 36.4%, 48.7% |
| No | 493 | 138.1 (16.4) | 83.3 (11.2) | 193/493 (39.1%) | 34.9%, 43.5% |
| **Current use of tobacco** | | | | | |
| Yes | 57 | 135.0 (16.9) | 80.6 (13.1) | 26/57 (45.6%) | 34%, 59.3% |
| No | 682 | 139.4 (18.1) | 83.2 (11.1) | 271/682 (39.7%) | 36.1%, 43.5% |
| **Current use of alcohol** | | | | | |
| Yes | 56 | 136.9 (16.6) | 84.4 (11.0) | 20/56 (35.7%) | 24.9%, 49.6% |
| No | 575 | 138.4 (18.3) | 82.5 (11.1) | 244/575 (42.4%) | 38.5%, 46.5% |
| Consumed previously and quit | 108 | 143.8 (16.5) | 85.2 (12.1) | 33/108 (30.6%) | 22.7%, 39.8% |
| **Current consumption of fruits** | | | | | |
| Yes | 661 | 139.2 (18.0) | 83.2 (11.4) | 263/661 (39.8%) | 36.1%, 43.6% |

| | | | | | |
|---|---|---|---|---|---|
| No | 78 | 137.8 (18.8) | 81.5 (10.7) | 34/78 (43.6%) | 33.6%, 55.3% |
| **Current consumption of red meat** | | | | | |
| Yes | 500 | 140.5 (17.5) | 85.0 (10.9) | 172/500 (34.4%) | 30.4%, 38.7% |
| No | 239 | 136.1 (18.8) | 78.9 (11.1) | 125/239 (52.3%) | 46%, 58.5% |
| **Salt intake per day**[†††] | | | | | |
| >=5 grams | 466 | 139.8 (17.3) | 84.2 (10.5) | 170/466 (36.5%) | 32.2%, 41.0% |
| <5 grams | 262 | 137.0 (18.5) | 80.1 (11.2) | 127/262 (48.5%) | 42.4%, 54.6% |
| **Physical activity** | | | | | |
| Moderate | 364 | 138.2 (18.3) | 81.5 (11.5) | 160/364 (44.0%) | 39.2%, 49.3% |
| Vigorous | 116 | 140.2 (20.3) | 83.6 (12.9) | 42/116 (36.2%) | 28.3%, 45.6% |
| **Sleep duration per day average** | | | | | |
| <7 hours | 234 | 138.9 (19.5) | 82.7 (11.6) | 97/234 (41.5%) | 35.3%, 47.9% |
| >=7 hours | 505 | 139.1 (17.3) | 83.2 (11.2) | 200/505 (39.6%) | 35.5%, 44% |
| **Duration of hypertension** | | | | | |
| <1 year | 143 | 135.9 (17.8) | 85.7 (10.7) | 56/143 (39.2%) | 32%, 47.7% |
| 1-4 years | 223 | 142.0 (17.1) | 85.3 (11.2) | 74/223 (33.2%) | 24.5%, 38.1% |
| >=5 years | 373 | 138.6 (18.5) | 80.7 (11.1) | 167/373 (44.8%) | 39.7%, 49.2% |

| | | | | | |
| --- | --- | --- | --- | --- | --- |
| **Cardiovascular disease (CAD/Heart failure/Stroke/PAD)** | | | | | |
| Yes | 156 | 138.0 (17.4) | 80.7 (11.2) | 69/156 (44.2%) | 36.7%, 52.1% |
| No | 583 | 139.4 (18.2) | 83.7 (11.3) | 228/583 (39.1%) | 35.3%, 43.2% |
| **Diabetes** | | | | | |
| Yes | 500 | 138.9 (17.1) | 82.6 (11.0) | 213/500 (42.6%) | 38.3%, 47% |
| No | 239 | 139.4 (19.9) | 84.0 (12.0) | 84/239 (35.1%) | 29.5%, 41.6% |
| **Chronic kidney disease** | | | | | |
| Yes | 138 | 141.0 (18.4) | 86.9 (10.4) | 47/138 (34.1%) | 26.7%, 42.3% |
| No | 601 | 138.6 (17.9) | 82.1 (11.3) | 250/601 (41.6%) | 37.8%, 45.7% |
| **Dyslipidaemia** | | | | | |
| Yes | 208 | 133.4 (16.9) | 78.2 (10.4) | 114/208 (54.8%) | 48%, 61.4% |
| No | 531 | 141.3 (18.0) | 84.9 (11.1) | 183/531 (34.5%) | 30.6%, 38.7% |
| **BP measurements in one year** | | | | | |
| <4 | 389 | 140.4 (18.4) | 82.8 (11.1) | 149/389 (38.3%) | 34.3%, 41.7% |
| >=4 | 87 | 132.9 (17.2) | 76.0 (11.8) | 50/87 (57.5%) | 47%, 67.3% |
| **Have home BP monitor** | | | | | |
| Yes | 178 | 137.6 (19.3) | 80.2 (10.7) | 82/178 (46.1%) | 38.9%, 53.4% |

| | | | | | |
|---|---|---|---|---|---|
| No | 561 | 139.6 (17.6) | 83.9 (11.4) | 215/561 (38.3%) | 34.5%, 42.5% |
| **Adherence to antihypertensive drugs** | | | | | |
| <6 days/week | 48 | 145.3 (17.3) | 85.0 (11.5) | 13/48 (27.1%) | 16.3%, 41.8% |
| >=6 days/week | 691 | 138.6 (18.0) | 82.9 (11.3) | 284/691 (41.1%) | 37.8%, 45.2% |
| **Number of antihypertensive drugs** | | | | | |
| 1 | 312 | 137.0 (15.8) | 82.9 (10.1) | 134/312 (42.9%) | 37.6%, 48.5% |
| 2 | 197 | 136.7 (18.4) | 82.2 (11.9) | 89/197 (45.2%) | 38.4%, 52.2% |
| 3 or more | 157 | 141.2 (18.6) | 82.7 (11.4) | 58/157 (36.9%) | 29.8%, 44.7% |

*Among old cases of hypertension (Previous documented diagnosis of hypertension and taking antihypertensive drugs/ Previous documented diagnosis of hypertension but not taking antihypertensive drugs). BP control defined as systolic BP <140 mmHg and diastolic BP <90 mmHg at the study visit.

† One participant reported sex as “other”. Percentages may not sum to 100% for these variables.

†† BMI data was missing for one participant. Percentages may not sum to 100% for these variables.

††† 11 participants reported salt intake reported as “don’t know”. Percentages may not sum to 100% for this variable.

CVD = cardiovascular disease, employed = government employee, non-Government employee or self-employed

***Table S3. Association between BP control and independent variables [ Multivariable mixed effects logistic regression]***

| Characteristics | BP Control n/N (%) (95% CI) | Adjusted OR (95% CI) | p-value |
| --- | --- | --- | --- |
| **Education** | | | |
| *None (Ref.)* | *51/99 (52%) (42%, 61%)* | - | |
| Primary school (class I-V) | 32/78 (41%) (31%, 52%) | 0.79 (0.38, 1.63) | 0.521 |
| Upper primary/middle school (class VI-VIII) | 52/148 (35%) (28%, 43%) | 0.71 (0.37, 1.37) | 0.303 |
| High school (class IX-XII) | 80/222 (36%) (30%, 43%) | 0.73 (0.39, 1.37) | 0.320 |
| Bachelor's/undergraduate, postgraduate, technical/vocational | 82/179 (46%) (39%, 53%) | 0.84 (0.43, 1.66) | 0.622 |
| **Employment** | | | |
| *Student, homemaker, retired, or unemployed (Ref.)* | *193/436 (44%) (40%, 49%)* | - | |
| Employed or self-employed | 104/290 (36%) (31%, 42%) | 0.94 (0.59, 1.49) | 0.783 |
| **Income** | | | |
| *<3000 or 3001-10000 (Ref.)* | *127/310 (41%) (36%, 47%)* | - | |
| 10001-50000 or >=50001 | 170/416 (41%) (36%, 46%) | 0.78 (0.51, 1.20) | 0.257 |
| **Age, years** | | **1.00 (0.98, 1.01)** | **0.864** |
| <50 years | 47/150 (31%) (24%, 39%) | - | - |
| 50-69 years | 183/407 (45%) (40%, 50%) | - | - |
| >=70 years | 67/169 (40%) (33%, 47%) | - | - |
| **Sex** | | | |
| *Male (Ref.)* | *156/411 (38%) (33%, 43%)* | - | |
| Female | 141/315 (45%) (39%, 50%) | 0.89 (0.55, 1.44) | 0.633 |
| **Insurance** | | | |
| *None (Ref.)* | *193/487 (40%) (35%, 44%)* | - | |
| Government or private | 104/239 (44%) (37%, 50%) | 1.37 (0.87, 2.16) | 0.177 |
| **Body Mass Index** | | **1.00 (0.97, 1.04)** | **0.905** |
| <25 kg/m2 | 132/318 (42%) (36%, 47%) | - | - |

| | | | |
|---|---|---|---|
| 25-29.9 kg/m2 | 101/278 (36%) (31%, 42%) | **-** | **-** |
| >=30 kg/m2 | 64/130 (49%) (41%, 58%) | **-** | **-** |
| **Diabetes** | | | |
| *No (Ref.)* | *84/235 (36%) (30%, 42%)* | *-* | |
| Yes | 213/491 (43%) (39%, 48%) | 1.16 (0.78, 1.73) | 0.468 |
| **Chronic Kidney Disease** | | | |
| *No (Ref.)* | *250/593 (42%) (38%, 46%)* | *-* | |
| Yes | 47/133 (35%) (28%, 44%) | 0.94 (0.56, 1.58) | 0.816 |
| **Dyslipidaemia** | | | |
| *No (Ref.)* | *183/519 (35%) (31%, 39%)* | *-* | |
| Yes | 114/207 (55%) (48%, 62%) | 1.15 (0.69, 1.92) | 0.596 |
| **Cardiovascular Disease** | | | |
| *No (Ref.)* | *228/573 (40%) (36%, 44%)* | *-* | |
| Yes | 69/153 (45%) (37%, 53%) | 1.07 (0.69, 1.68) | 0.757 |
| **Thyroid Disease** | | | |
| *No (Ref.)* | *260/647 (40%) (36%, 44%)* | *-* | |
| Yes | 37/79 (47%) (36%, 58%) | 0.92 (0.54, 1.56) | 0.746 |
| **Tobacco Current** | | | |
| *No (Ref.)* | *271/673 (40%) (37%, 44%)* | *-* | |
| Yes | 26/53 (49%) (36%, 62%) | 1.31 (0.64, 2.65) | 0.457 |
| **Alcohol Current** | | | |
| *Never (Ref.)* | *244/568 (43%) (39%, 47%)* | *-* | |
| Regularly/occasionally/consumed previously and quit | 53/158 (34%) (27%, 41%) | 0.76 (0.47, 1.22) | 0.253 |
| **Salt** | | | |
| *<5 grams (Ref.)* | *127/261 (49%) (43%, 55%)* | *-* | |
| >=5 grams | 170/465 (37%) (32%, 41%) | 0.66 (0.45, 0.97) | 0.035 |
| **Moderate physical activity or vigorous activity** | | | |
| *No (Ref.)* | *131/353 (37%) (32%, 42%)* | *-* | |
| Yes | 166/373 (45%) (40%, 50%) | 1.02 (0.68, 1.52) | 0.922 |
| **Sleep Duration** | | **1.03 (0.93, 1.15)** | **0.571** |

| | | | |
|---|---|---|---|
| <7 hours | 97/230 (42%) (36%, 49%) | - | - |
| >=7 hours | 200/496 (40%) (36%, 45%) | - | - |
| **Number of BP measurements in the last one year** | | **1.11 (0.97, 1.27)** | **0.133** |
| **Current antihypertensive therapy** | | | |
| *Monotherapy (Ref.)* | *134/310 (43%) (38%, 49%)* | - | |
| Dual therapy | 89/196 (45%) (39%, 52%) | 0.98 (0.65, 1.49) | 0.942 |
| Triple therapy | 38/101 (38%) (29%, 47%) | 0.66 (0.39, 1.10) | 0.112 |
| Multiple therapy (4 or more drugs) | 20/50 (40%) (28%, 54%) | 0.83 (0.41, 1.66) | 0.596 |
| Naive (not on any drug) | 16/69 (23%) (15%, 34%) | 0.51 (0.26, 0.97) | 0.042 |
| **Current consumption of red meat** | | | |
| *No (Ref.)* | *125/236 (53%) (47%, 59%)* | - | |
| Yes | 172/490 (35%) (31%, 39%) | 0.70 (0.47, 1.04) | 0.079 |

**Note:** Analyses used complete cases from the mixed-effects logistic regression. Of 739 eligible unique participants, 726 were included and 13 were excluded. BP control n/N (%), Wilson 95% CIs, adjusted ORs, and p-values refer to this same regression sample; denominators are category-specific within the model sample.

**Exclusion details:** BMI=1 (missing) ; Salt intake=11 (Didn't know/ Not reported); Sex= 1 (Other)

BP control defined as systolic BP <140 mmHg and diastolic BP <90 mmHg at the study visit.

BP Control % (95% CI) represents crude prevalence within each category

Adjusted odds ratios (OR) obtained from multivariable mixed-effects logistic regression including all variables in the table as covariates.

All models adjusted for clustering by study site (random intercept)

Ref. = reference category; CI = confidence interval.

p-values are from Wald tests for individual categories versus reference.

Continuous variables (Age, BMI, sleep duration, Number of BP measurements in the last one year) were included in the regression model as continuous measures; For descriptive purposes, categories are shown in BP control columns

***Table S4. Types of Antihypertensive Therapy Modifications***

| Type of Modification | n (out of 106*) | Percentage |
|---|---|---|
| Addition of a new drug | 35 | 33% |
| Discontinuation of current drug and addition of a new drug | 19 | 18% |
| Change in dose of current drug | 16 | 15% |
| Discontinuation of a current drug | 14 | 13% |
| Addition of a new drug and change in dose of current drug | 8 | 8% |
| Change in frequency of current drug | 5 | 5% |
| Addition of a new drug and change in frequency of current drug | 2 | 2% |
| Discontinuation of a drug and change in frequency of current drug | 2 | 2% |
| Change in both frequency and dose of current drug | 2 | 2% |
| Discontinuation of a drug + addition of a new drug + change in dose of current drug | 1 | 1% |
| Discontinuation of a drug + addition of a new drug + change in frequency of current drug | 1 | 1% |
| Change in both frequency and dose of a current drug and change in dose of another current drug | 1 | 1% |

* Participants who were receiving antihypertensive drugs at enrolment, had uncontrolled BP, and had modifications done to their antihypertensive treatment.

***Table S5. Antihypertensive drugs therapy prescribed as initial therapy in participants newly diagnosed with hypertension and not receiving antihypertensive drugs***

| Antihypertensive drugs | (n/N) Participants % | Mean BP before initiation of antihypertensive drugs therapy, mmHg |
| --- | --- | --- |
| **Monotherapy** | **(31/57) 54%** | **149/94** |
| Telmisartan 20 mg | (13/31) 42% | 150/95 |
| Telmisartan 40 mg | (8/31) 26% | 147/94 |
| Cilnidipine 10 mg | (3/31) 10% | 144/92 |
| Amlodipine 5 mg | (1/31) 3% | 160/90 |
| Amlodipine 20 mg | (1/31) 3% | 148/90 |
| Olmesartan 20 mg | (1/31) 3% | 151/67 |
| Olmesartan 40 mg | (1/31) 3% | 153/92 |
| Metoprolol 47.5 mg | (1/31) 3% | 155/100 |
| Bisoprolol 1.25 mg | (1/31) 3% | 149/98 |
| Propranolol 10 mg | (1/31) 3% | 140/100 |
| **Dual therapy** | **(17/57) 30%** | **152/95** |
| Hydrochlorothiazide 12.5 mg + Telmisartan 40 mg | (3/17) 18% | 151/96 |
| Telmisartan 40 mg + Chlorthalidone 12.5 mg | (3/17) 18% | 149/92 |
| Telmisartan 40 mg + Chlorthalidone 6.25 mg | (2/17) 12% | 157/100 |
| Telmisartan 40 mg + Amlodipine 5 mg | (2/17) 12% | 173/97 |
| Telmisartan 40 mg + Cilnidipine 10 mg | (2/17) 12% | 146/94 |
| Amlodipine 10 mg + Cilnidipine 10 mg | (1/17) 6% | 146/94 |
| Amlodipine 5 mg + Cilnidipine 10 mg | (1/17) 6% | 142/94 |
| Cilnidipine 20 mg + Metoprolol 25 mg | (1/17) 6% | 146/92 |
| Benidipine 8 mg + Furosemide 40 mg | (1/17) 6% | 150/100 |
| Nifedipine 10 mg + Torsemide 10 mg | (1/17) 6% | 140/90 |
| **Triple therapy** | **(9/57) 16%** | **147/95** |
| Cilnidipine 10 mg + Hydrochlorothiazide 12.5 mg + Telmisartan 40 mg | (7/9) 78% | 146/94 |
| Chlorthalidone 6.25 mg + Cilnidipine 10 mg + Telmisartan 40 mg | (2/9) 22% | 152/97 |
